# Study protocol for an evaluation of the Clinical Usefulness of Measurement-Based and AI-Supported Care in the Treatment of Depression: An Open-Label, Feasibility Randomized Controlled Trial

**DOI:** 10.64898/2026.12.02.26369263

**Authors:** Noriko Takasaki Tamura, Yuki Kobayashi, Kozaburo Shimizu, Kanako Sasao, Mayumi Hiruma, Nami Nagamatsu, Yumiko Kondo, Yuko Hara, Seiji Hongo, Toshiaki Kikuchi

## Abstract

**Introduction:** Measurement-based care (MBC) has been shown to accelerate treatment response, improve adherence, and increase rates of remission in depression. Although some clinical guidelines recommend implementing MBC, routine symptom measurement can require additional effort. Furthermore, to improve remission rates during initial treatment, it is essential to tailor interventions to individual patient characteristics. To address these needs, we developed Optima-D, a treatment optimization tool that incorporates regular symptom assessments (MBC) and offers remission prediction and treatment support. This study aims to evaluate the clinical utility of Optima-D compared to treatment as usual (TAU) in adult patients with depression.

**Methods and Analysis:** This is a two-arm, multicenter, open-label randomized controlled trial targeting 42 adult outpatients diagnosed with major depressive disorder according to DSM-5 criteria. Participants will be stratified by Hamilton Depression Rating Scale (HAM-D) score and physician in charge and then randomized to either the intervention group (treatment with Optima-D consultation) or the control group (TAU only). The primary outcome is the change in patient satisfaction, measured by the Client Satisfaction Questionnaire (CSQ-8) from baseline to week 12. Secondary outcomes include the level of shared decision-making assessed by the SDM-Q-9, depression remission rates (HAM-D ≤7 or MADRS ≤9), tool usability (free-text descriptions), agreement between treatment options presented by the tool and actual treatments, tool safety (adverse events and causal relationships), and continuation rates of tool use (dropout rates).

**Ethics and dissemination:** Ethical approvals were obtained from the institutional ethics review board of each study site.

**Trial registration number:** UMIN 000056333; https://center6.umin.ac.jp/cgi-open-bin/ctr/ctr_view.cgi?recptno=R000064344

**STRENGTHS AND LIMITATIONS OF THIS STUDY:**

- This study evaluates the clinical usefulness, acceptability, and feasibility of Optima-D, a novel tool integrating measurement-based care and AI-supported treatment support.
- The utility of Optima-D is evaluated in a randomized controlled trial conducted across two distinct clinical settings: a university hospital and a community psychiatric clinic.
- The relatively small sample size may limit the generalizability of the findings.
- The study sites are restricted to urban areas, which may limit the applicability of the results to rural populations.

## INTRODUCTION

Measurement-Based Care (MBC) is a medical model in which patient symptoms and other relevant clinical indicators are quantitatively assessed using standardized measures to inform treatment planning. In psychiatry, the use of rating scales for such quantification is recommended to complement traditional physician-led clinical assessments 1). Recently, treatment guidelines in several countries, including the United States, Canada, the United Kingdom and Japan, have advocated for the implementation of MBC 2) 3).

It is crucial to understand that while Measurement-Based Care (MBC) is inherently based on measurement, this does not mean that clinical decisions are derived solely from quantitative data. Rather, MBC is conceptualized as “a procedure for systematic data collection that directly informs decisions about care” 4). In addition to the mere administration of rating scales, MBC involves collaborative decision-making (shared decision-making, hereafter SDM) by sharing the results with patients and reflecting them in treatment planning 2).

Previous research indicates that when MBC is used for adult patients with depression, treatment response (a reduction of 50% or more in HAM-D scores) and remission occur earlier than with standard treatment (for response, 5.6 weeks compared with 11.6 weeks; for remission, 10.2 weeks compared with 19.2 weeks) 5). Furthermore, systematic reviews and meta-analyses for adult depression have shown that MBC significantly outperforms standard care in terms of remission rates, symptom severity improvement, and medication adherence 2).

While MBC has proven effective, it has not been widely adopted in clinical settings. Even in the U.S., only 18% of physicians reported using assessments in their clinical practice 6). Several barriers to implementing MBC have been reported, including the additional burden of conducting assessments, the difficulty of comprehensive evaluations, and reluctance and concerns among both physicians and patients to such quantification. In order to promote and disseminate MBC while minimizing burden, a new medical system must be established to generate sufficient evidence, including the development of a standardized system for regularly measuring evaluation scales and support using digital tools and other innovative solutions.

Against this background, our research team developed and evaluated an AI-supported tool utilizing a SAiL (imitation learning technology) and performing inference via machine learning for Measurement-Based and AI-Supported Care in the treatment of depression (Optima-D). First, we constructed a prognostic model for predicting remission of depression using clinical data from approximately 300 participants in a clinical study conducted at our university (“Model construction for optimizing treatment of depression integrating medical information”, Ethics Committee approval number: 20221140). Second, we developed an alpha version of the AI-supported tool for depression treatment that integrates three key functions: (1) listing treatment options based on the remission prediction model developed in the previous study, (2) regular monitoring of clinical scales, and (3) assistance with treatment procedures aligned with clinical guidelines. Next, we evaluated satisfaction with this AI-supported care in 20 patients with depression (“Satisfaction survey on a tool to optimize treatment of depression by integrating medical information: a prospective cohort study”, Ethics Committee approval number: 20241035). In that study, quality of life (WHO-QOL) and treatment satisfaction (CSQ-8J) significantly improved after the intervention (t(19) = 4.14, p = .001; t(19) = 4.16, p = .001, respectively) 7). Although depressive symptoms measured by GRID-HAMD, MADRS and BDI-Ⅱ also improved, the changes were not statistically significant. These findings suggest that the tool may support both physicians and patients in appropriate decision-making and timely interventions by longitudinally monitoring and sharing changes in depressive symptoms.

Based on these findings, we defined this AI-supported care model as Measurement-Based and AI-Supported Care (MBAIC). This study aims to evaluate the clinical usefulness of MBAIC in the treatment of depression, specifically focusing on treatment satisfaction and clinical symptom improvement among adult patients with depression in an open-label randomized controlled trial.

### Objectives

The aim of this study is to evaluate the clinical usefulness of Measurement-Based and AI-Supported Care in the treatment of depression for adult patients with major depressive disorder and their attending psychiatrists.

## METHODS and ANALYSIS

### Study design and setting

The MBAIC study is a 12-week, two-arm, multicenter, open-label randomized controlled trial (Figure 1). The trial registration number in UMIN-CTR is UMIN000056333. Recruitment started on April 1, 2025, and was completed on March 31, 2026. The study is conducted at a university hospital (Keio University Hospital) and an outpatient clinic (Himorogi Psychiatric Institute) in Tokyo. The two study sites possess distinct institutional characteristics. The university hospital functions as an academic medical center that integrates clinical care, research, and education, providing advanced psychiatric treatments. Patients visiting the university hospital are typically referred by primary care physicians or other clinics and often have a history of prior psychiatric treatment. In contrast, the outpatient clinic serves as a primary psychiatric care provider in the community, is accessible to a broader population, and manages a wide range of patients, including those with milder symptoms.

**Figure 1.**
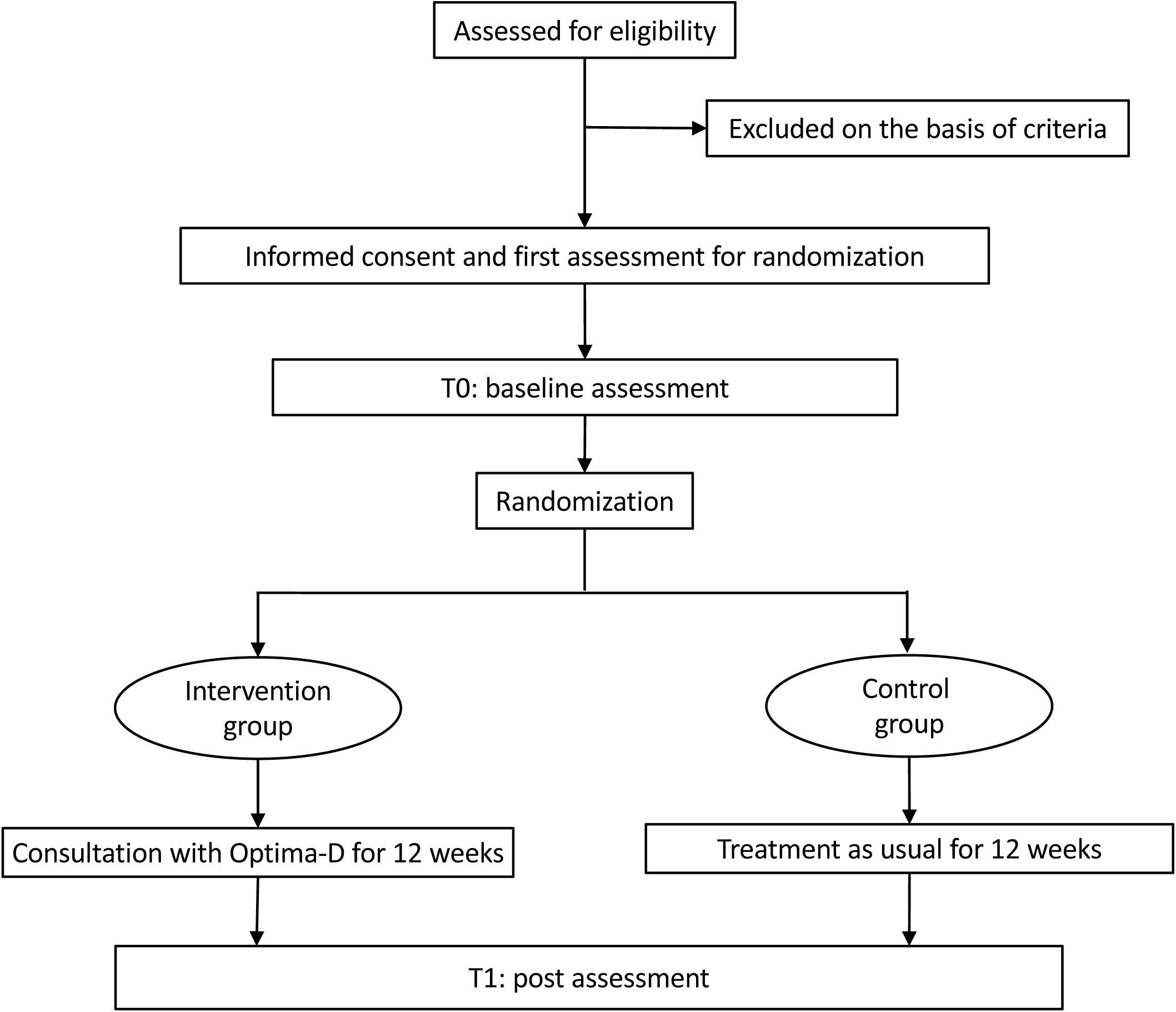
CONSORT flow diagram

This study protocol has been written in accordance with the Standard Protocol Items: Recommendations for Interventional Trials guideline 8) (Table 1).

**Table 1.**
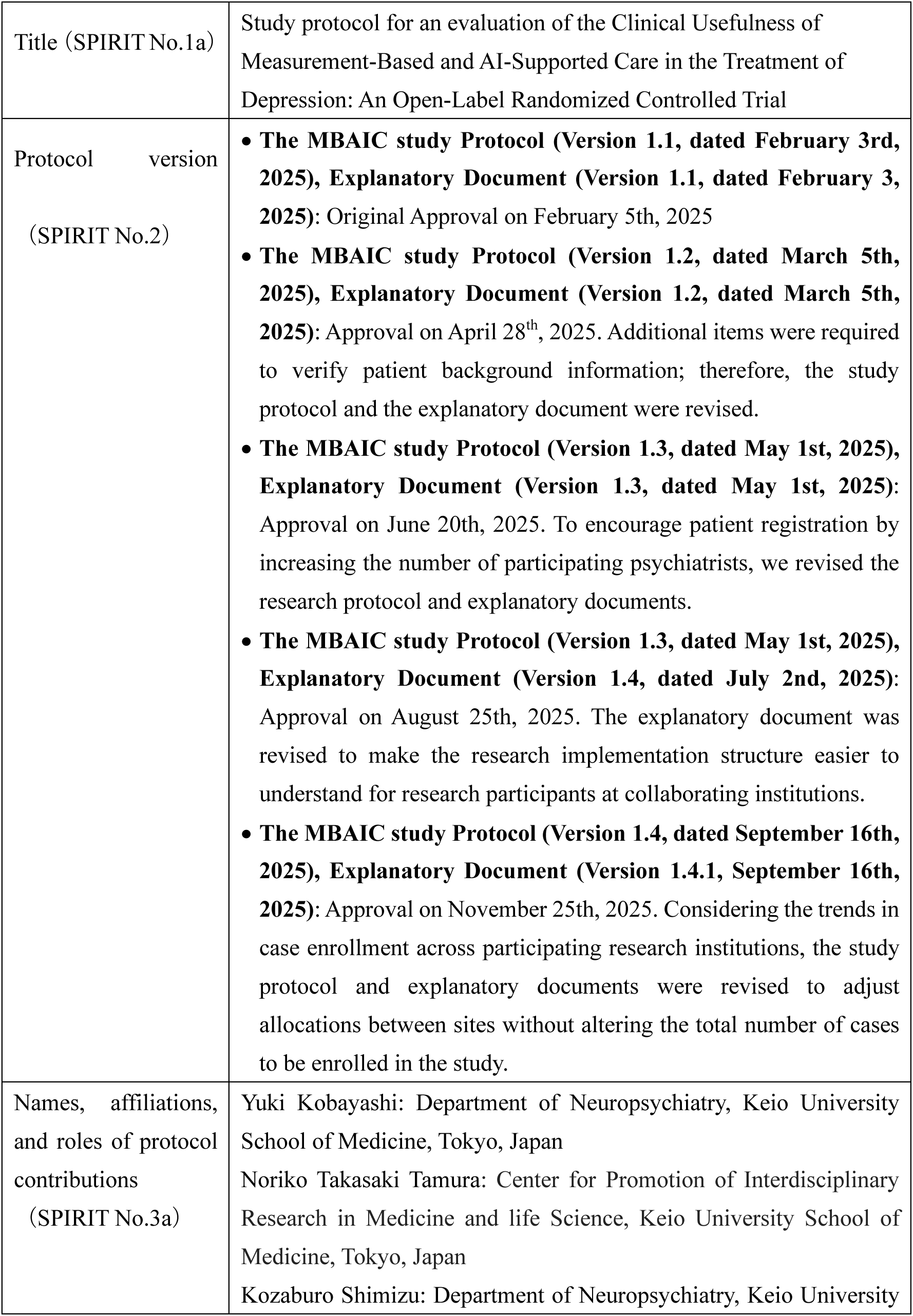
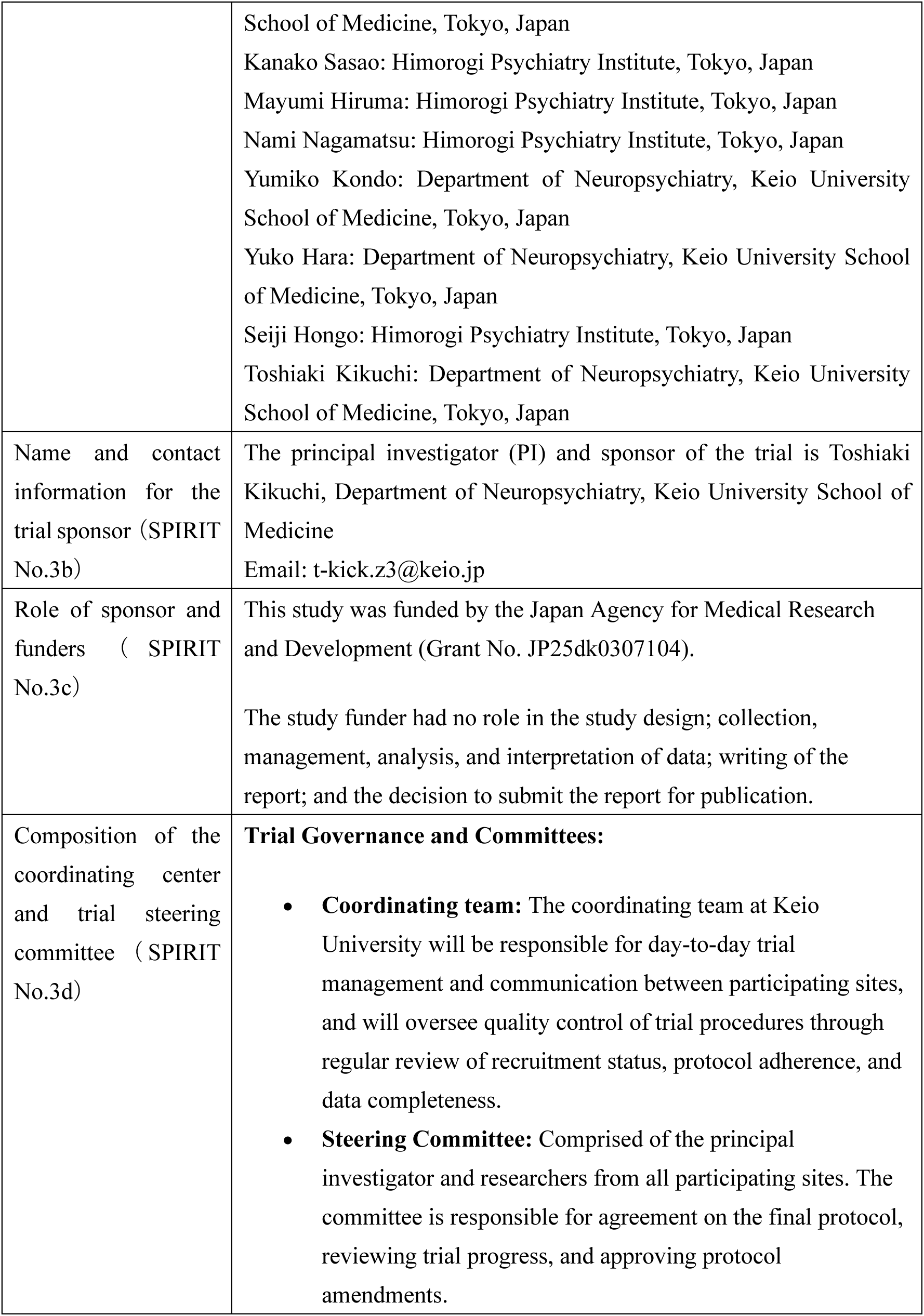
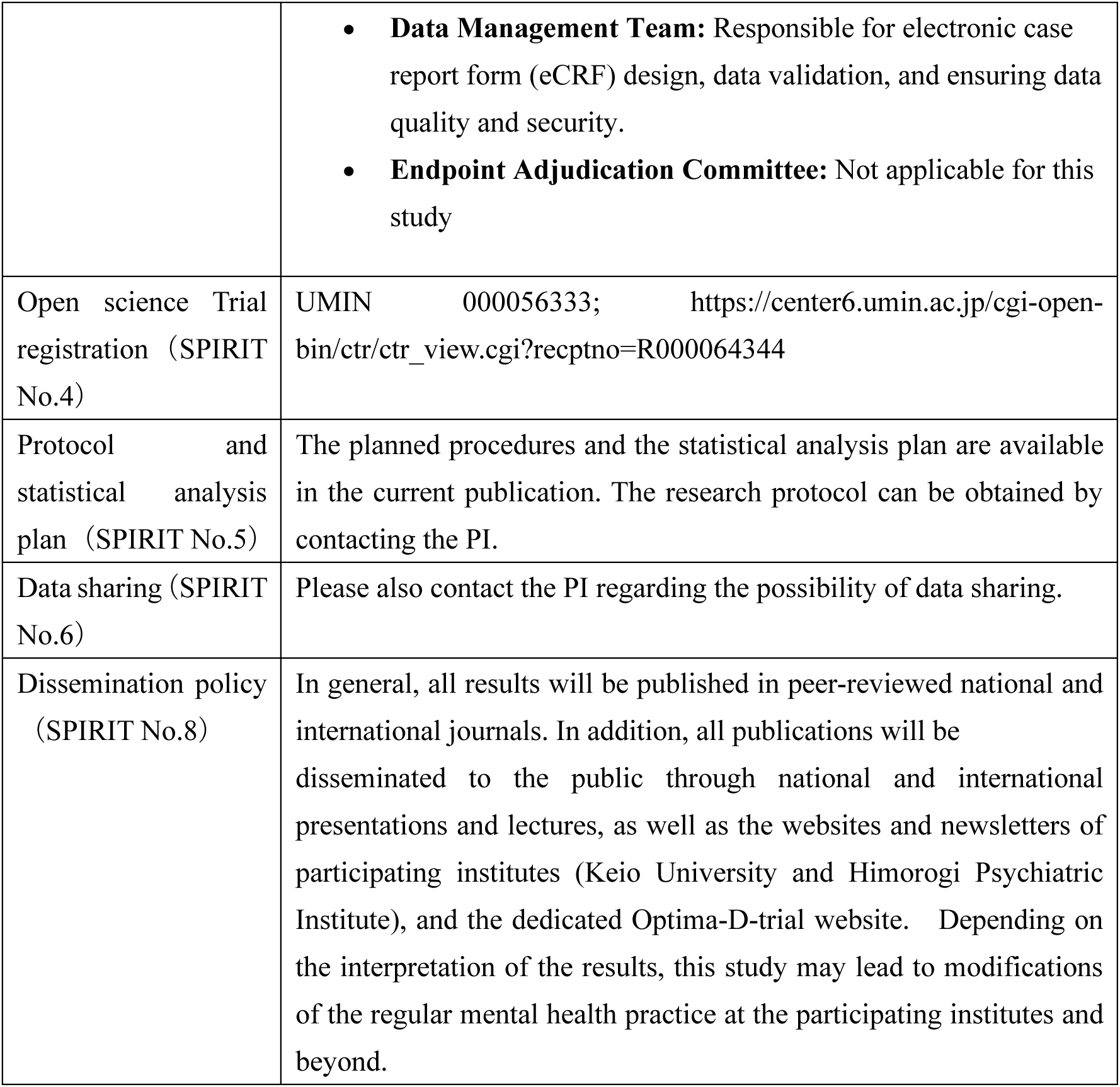
Administrative information.

Although this protocol was prepared according to the SPIRIT recommendations, we also provide key information on the AI-supported component of Optima-D to enhance transparency regarding its intended use, input data, outputs, and the role of clinician judgement.

### Participants

#### Inclusion criteria

Outpatients were eligible for the study if they met the following inclusion criteria: a) meeting the diagnostic criteria for major depressive disorder according to DSM-5; b) aged 18-75 years; and c) understanding the purpose and content of this study and providing written informed consent to participate. Medical doctors were eligible if they met the following inclusion criteria: a) outpatient psychiatrists in charge of the patients in this study; and b) understanding the purpose and content of this study and providing written informed consent to participate.

#### Exclusion criteria

The exclusion criteria for patients were as follows: a) a history of severe organic brain lesions or cognitive dysfunction; b) a clinically diagnosed life-threatening or unstable physical condition at the time of screening; c) inability to visit the hospital or medical clinic more than twice within 3 months after participation in the study; d) participation in the previous pilot study, “Satisfaction survey on a tool to optimize treatment of depression by integrating medical information: a prospective cohort study” (Ethics Committee approval number: 20241035); and e) being judged by the principal investigator to be ineligible for the study. This specific criterion was established a priori in the IRB-approved protocol as an ethical safety net to protect patients from unforeseen risks or disadvantages of trial participation (e.g., unexpected acute deterioration of comorbid conditions) based on medical judgment. The exclusion criterion for psychiatrists was participation in the previous pilot study, “Satisfaction survey on a tool to optimize treatment of depression by integrating medical information: a prospective cohort study”.

### Procedures

#### Recruitment

For patients already receiving treatment at the research sites, brief information about the MBAIC study will be provided by their treating psychiatrist. If the patient shows interest in the study, the MBAIC study team will explain the details of the study, including the benefits and risks of participation. If the patient agrees to participate, written consent will be obtained after eligibility has been assessed by clinical psychologists in the study team. For randomization, the severity of depressive symptoms will be evaluated using the GRID-Hamilton Depression Rating Scale (GRID-HAMD) by a clinical psychologist in the study team. All assessors in this study have received GRID-HAMD and Montgomery–Åsberg Depression Rating Scale (MADRS) training. For participating psychiatrists, written consent will be obtained following explanation of the study outline by the principal investigator (TK). In order to reach the target sample size, the registration status at each study site will be shared on a regular basis.

#### Randomization and blinding

Eligible outpatients are randomly assigned to either the intervention group (consultation with Optima-D) or the control group (treatment as usual) with a 1:1 allocation. Randomization is conducted centrally at another university, independent of the study group, using a web-based randomization application system, stratified by treating physician and depressive symptom severity (HAM-D-17 score ≥14 or ≤13). Due to the nature of the intervention, neither the participants nor the psychiatrists can be masked to allocation status.

#### Baseline assessment

For outpatient participants, demographic and clinical data will be collected, including age, gender, race, marital status, number of children, residential status, educational level, employment or schooling status, occupation, chief complaint, duration of the current and lifetime episodes of depression, number of lifetime depressive episodes, past suicide attempts, history of hospitalization, first episode or recurrence of depression, history of depression treatment including pharmacotherapy, electroconvulsive therapy (ECT), structured psychotherapy, past medical history, family history, addiction, and traumatic events. Evaluator-rated depressive symptoms will be assessed with the GRID-HAMD and MADRS. Self-reported depressive symptoms will be assessed with the Beck Depression Inventory Scale-Second edition (BDI-II). Interpersonal trust in the attending physician will be assessed with the Trust in Physician Scale (TPS), and satisfaction with mental healthcare will be assessed with the Client Satisfaction Questionnaire-8 (CSQ-8). The 9-Item Shared Decision-Making Questionnaire (SDM-Q-9) will be used to assess the extent of involvement in the decision-making process from the patient’s perspective.

For participating psychiatrists, demographic data will be collected, including age, gender, medical history, psychiatric history, and participation in the project of Effectiveness of Guideline for Dissemination and Education in psychiatric treatment (EGUIDE). EGUIDE aims to educate young psychiatrists in Japan and disseminate psychiatric treatment guidelines. Proficiency in EGUIDE will be evaluated using a self-reported 10-point scale. The 9-Item Shared Decision-Making Questionnaire for physicians (SDM-Q-Doc) will be used to assess the extent of involvement in the decision-making process from the psychiatrist’s perspective.

The details of each measurement item were described in the section of Instruments.

### Intervention

#### Measurement-Based and AI-Supported Care (Optima-D)

Figures 2 and 3 show the framework of Optima-D. Optima-D includes functions for periodically monitoring patients’ depressive symptoms using the BDI-II, presenting possible treatment options, and supporting subsequent treatment recommendations based on clinical guidelines and expert consensus.

**Figure 2.**
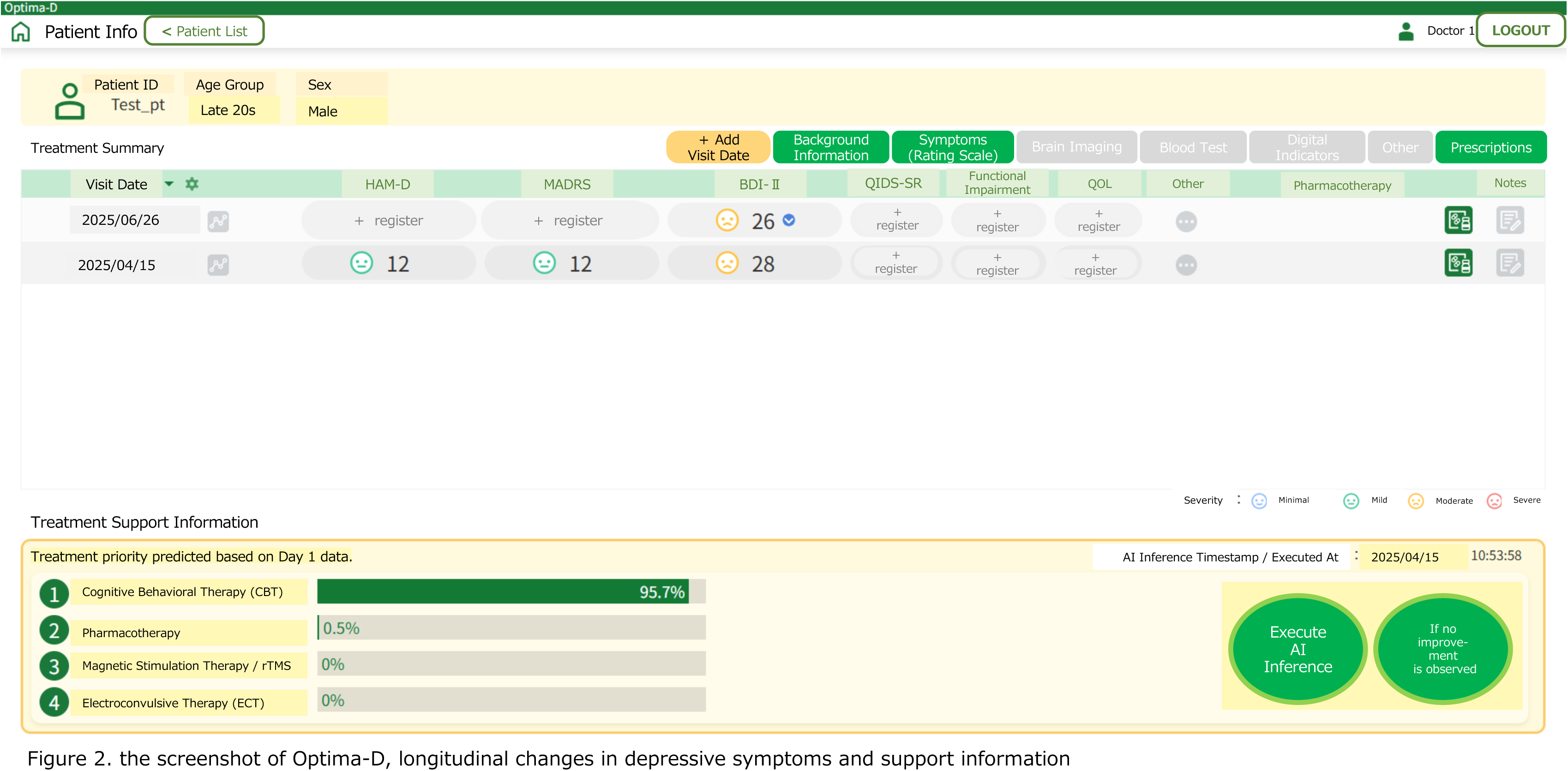
The screenshot of the Optima-D - longitudinal changes in depressive symptoms and support information about initial treatment selection using AI.

**Figure 3.**
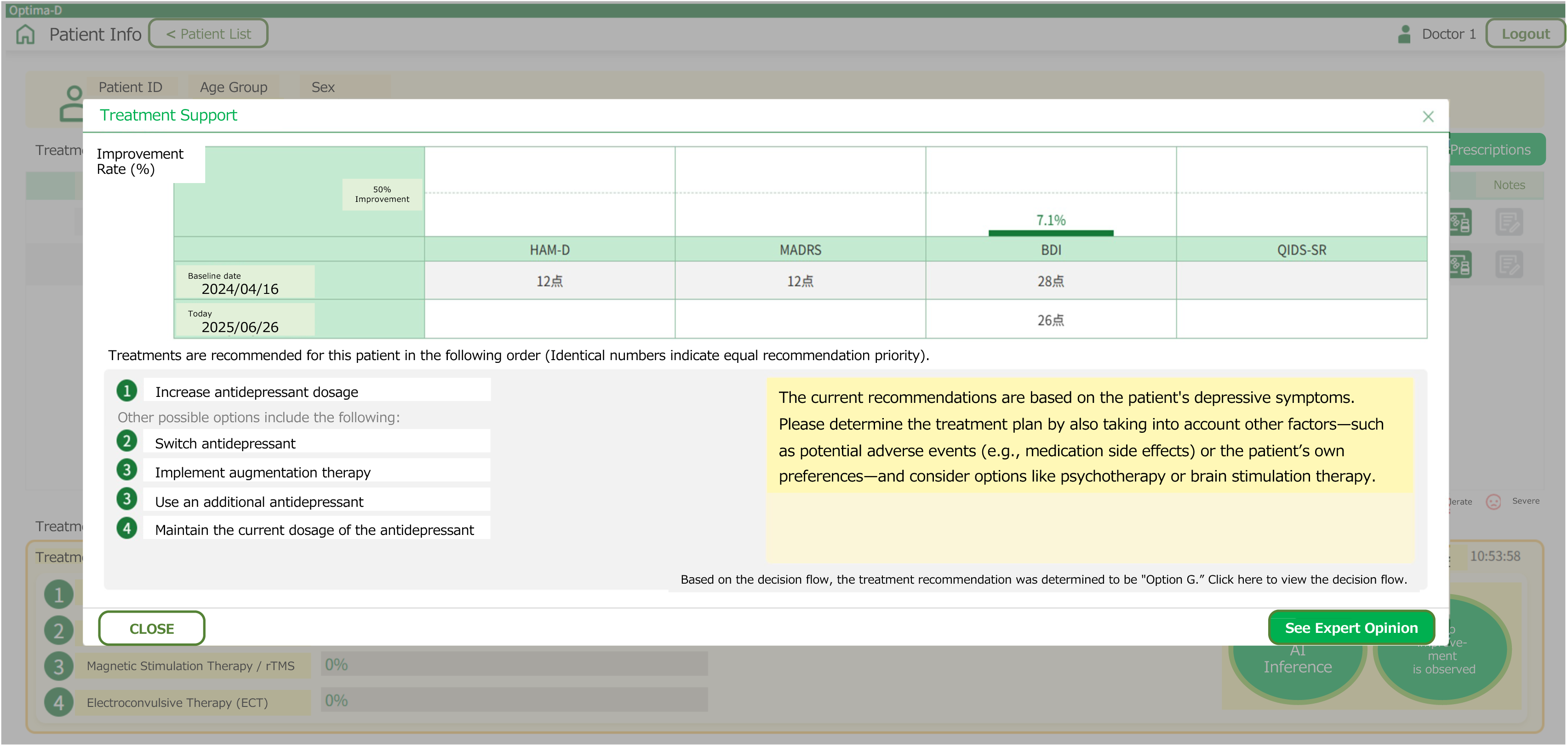
The screenshot of the Optima-D - Changes in depressive symptoms and proposals for subsequent treatment based on those changes.

Optima-D is designed as a clinical decision-support tool and is not intended to replace clinician judgement. The final treatment decision is made by the treating psychiatrist through consultation with the patient. The treatment options presented by Optima-D are not mandatory recommendations; rather, they are used as supportive information to facilitate shared decision-making between the psychiatrist and the patient. The remission prediction model embedded in Optima-D is fixed during the study period and will not be updated or modified using data collected in this trial.

The input data for Optima-D include patient background information, such as sex, age, family-related information, employment status, educational history, number of previous depressive episodes, duration of illness, previous treatment history, history of suicide attempts, duration from onset to treatment initiation, history of hospitalization, history of electroconvulsive therapy, history of structured psychotherapy, and current medications. In addition, depressive symptom severity assessed using the HAM-D, MADRS, and BDI-II is entered into the system. Based on these data, Optima-D presents the estimated probability of remission for each treatment option, including pharmacotherapy, cognitive behavioural therapy, electroconvulsive therapy, and repetitive transcranial magnetic stimulation.

If the treating psychiatrist judges that the information or treatment options presented by Optima-D are clinically inappropriate for an individual patient, the psychiatrist is not required to follow them. In such cases, treatment is provided according to the psychiatrist’s clinical judgement and usual clinical practice. If an adverse event occurs during the study period, the treating psychiatrist will provide appropriate clinical management in accordance with usual care and the study protocol. Additionally, patient background information and objective depression scale scores (HAM-D and MADRS) evaluated at baseline are displayed on the Optima-D screen. Participants allocated to the intervention group complete a questionnaire about their depressive symptoms (BDI-Ⅱ) prior to their consultation, and their treating psychiatrists conduct the consultation while referring to Optima-D in addition to providing treatment as usual. Because Japanese psychiatric prescribing regulations require patients to visit the clinic at least once a month, Measurement-Based and AI-Supported Care is provided at least twice during the 12-week intervention period. For safety reasons, the psychiatrist must immediately record any serious adverse event in the medical record.

#### Treatment as Usual

Participants allocated to both the intervention group and the control group continue treatment as usual with their treating psychiatrist. If they receive pharmacotherapy, no restrictions are placed on the pharmacotherapy provided.

#### Discontinuations

If patients meet any of the following criteria, the treating psychiatrist will discontinue the study intervention and the MBAIC study team will explain this to the participant and record the date and reason for discontinuation.

1. The patient develops a manic episode during the study period.
2. A serious organic brain lesion is found to exist during the study period.
3. The patient develops a serious physical illness during the study period.
4. The patient is found to have active suicidal ideation during the study period.
5. The study subject withdraws consent to participate in the study
6. The principal investigator judges that discontinuation of participation in this study is clearly necessary.
7. The Ethics Committee instructs to discontinue the study.

#### Outcome measures

The outcome measure and schedule of assessments are shown in table 2.

**Table 2.** The outcome measure and schedule of assessments.

| **Timepoint** | **Upon consent** | 0 week (T1) | **1- 11 weeks** | 12 ± 4 weeks (T2) |
|---|---|---|---|---|
| Enrolment |  |  |  |  |
| Eligibility screen | × |  |  |  |
| Informed consent for patients | × |  |  |  |
| Informed consent for MD | × |  |  |  |
| Allocation | × |  |  |  |
| Assessments |  |  |  |  |
| Patients |  |  |  |  |
| Sociodemographic data |  | × |  |  |
| HAM-D |  | × |  | × |
| MADRS |  | × |  | × |
| BDI-II |  | × | ×<sup>a</sup> | × |
| CSQ |  | × |  | × |
| TPS |  | × |  | × |
| SDM-Q-9 |  | × |  | × |
| Adverse event |  | × |  | × |
| Expression of sentiment for the clinical use of Optima-D |  |  |  | × |
| MD |  |  |  |  |
| Sociodemographic data |  | × |  |  |
| SDM-Q-Doc |  | × |  | × |
| Expression of sentiment for the clinical use of Optima-D |  |  |  | × |

a: Intervention group only.

#### Primary outcome

The primary outcome is the change in patient satisfaction with treatment assessed using the CSQ-8J from baseline to week 12. Because this study is a pilot/feasibility randomized controlled trial aimed at evaluating the clinical usefulness, acceptability, and feasibility of Measurement-Based and AI-Supported Care, rather than a definitive efficacy trial, the CSQ-8J was selected as the primary outcome instead of symptom-based measures such as the HAM-D or MADRS, or shared decision-making measures such as the SDM-Q-9. Furthermore, higher patient satisfaction with treatment is associated with higher adherence to treatment 9) as well as symptom improvement 10).

#### Secondary outcome

The secondary outcomes include:

1. The consistency rate between the Shared Decision Making evaluated by the patient (SDM-Q-9) and evaluated by the physician (SDM-Q-Doc) from baseline to week 12.
2. Remission of depression, defined as a HAM-D score ≤7 or a MADRS score ≤9 at week 12.
3. Usability of Optima-D evaluated by patients, including issues with the tool assessed through free-text descriptions.
4. Usability of Optima-D evaluated by physicians, including issues with the tool assessed through free-text descriptions; implementation rate, defined as the consistency rate between treatment options presented by Optima-D and the treatment actually provided by the physician; safety of the tool, including the presence of adverse events and causal relationships with this study; and continuation of tool use, assessed by dropout rate.

#### Instruments

##### GRID-Hamilton Depression Rating Scale (GRID-HAMD)

The GRID-HAMD is a gold-standard semi-structured interview consisting of 17 items for assessing the severity of depressive symptoms over the past week. The GRID-HAMD is scored based on depressive symptom intensity and symptom frequency according to the Structured Interview Guide for the Hamilton Depression Rating Scale (SIGH-D), a standardized semi-structured interview designed to improve the inter-rater reliability of HAMD scoring 11). The Japanese version of the GRID-HAMD has excellent reliability 12).

##### Montgomery–Åsberg Depression Rating Scale (MADRS)

The MADRS is a semi-structured interview consisting of 10 items rated on a 7-point scale (from 0 to 6) for assessing the severity of depressive symptoms in individuals 18 years and older over the past week. The MADRS is an adaptation of the HAM-D and has high sensitivity to change over time. The reliability both the original version 13) and the Japanese version 14) have been established.

To ensure the quality and consistency of the GRID-HAMD and MADRS, all clinical raters will undergo training before the commencement of the study. The training contains lectures, training videos and mock interviews to ensure consistency across raters.

##### Beck Depression Inventory Scale-Second edition (BDI-II)

The BDI-II is a widely used self-report questionnaire that measures the severity of depressive symptoms over the past two weeks 15). The Japanese version of the BDI-II demonstrated internal consistency and item homogeneity 16).

##### 9-Item Shared Decision Making Questionnaire (SDM-Q-9 / SDM-Q-Doc)

The 9-Item Shared Decision-Making Questionnaire is one of the most frequently applied instruments for assessing the extent of involvement in the decision-making process from the patient’s perspective (SDM-Q-9) and from the physician’s perspective (SDM-Q-Doc). The reliability, validity and internal consistency of the Japanese version of both the SDM-Q-9 17) and SDM-Q-Doc 18) have been previously established.

##### Trust in Physician Scale (TPS)

The TPS is an 11-item self-report instrument used to assess interpersonal trust in the patient’s individual physician. Each item is rated on a 5-point Likert scale from 1 = strongly disagree to 5 = strongly agree. The reliability and validity of both the original version 19) and the Japanese version 20) have been established.

##### Client Satisfaction Questionnaire-8 (CSQ-8)

The Client Satisfaction Questionnaire-8 is one of the most widely used instruments for measuring client satisfaction in mental healthcare settings. It consists of 8 items rated on a 4-point scale from excellent to poor. The reliability and validity of the CSQ-8 21) and its Japanese version have been confirmed 22).

#### Sample size

The sample size of this study is 42 outpatients and 9 psychiatrists. Based on the previous pilot study 7), we calculated the sample size for the CSQ-8 using a two-sample t-test, assuming a mean of 22.85 for the control group and 26.4 for the intervention group, a standard deviation of 4.0, an alpha error of 0.05, and a power of 0.8. Although this feasibility trial is not intended for definitive hypothesis testing, this sample size is sufficient to evaluate the feasibility of the study procedures and to obtain preliminary estimates of effectiveness for planning a future definitive RCT.

#### Statistical analysis

The primary analysis will be conducted using the full analysis set, which will include all randomized patients with baseline data, according to the group to which they were allocated. The primary outcome will be the change in the CSQ-8J total score from baseline (week 0, T1) to week 12 (T2). The between-group difference in change over time will be estimated using a linear mixed-effects model, with group (Optima-D consultation vs treatment as usual), time point (T1 vs T2), and the group-by-time interaction as fixed effects, and a participant-specific random intercept. The group-by-time interaction term will be used to estimate the intervention effect. Results will be presented as adjusted mean differences with 95% confidence intervals and corresponding p values.

The model will include the stratification factor for baseline depression severity, defined by the HAM-D score at randomization, as a covariate. Treating psychiatrist and other clinically relevant baseline characteristics, such as age, sex, baseline depression severity, may be included as covariates in exploratory adjusted analyses, taking into account the limited sample size. As a sensitivity analysis, the amount of change in the CSQ-8J score from baseline to week 12 will also be compared between the two groups using the Mann–Whitney U test.

Secondary outcomes will be analyzed according to their measurement properties. Continuous outcomes, such as SDM-Q-9, SDM-Q-Doc, HAM-D, MADRS, BDI-II, and TPS scores, will be analyzed using similar mixed-effects models where appropriate. Binary outcomes, such as remission status, will be summarized by treatment group and compared using Fisher’s exact test or logistic regression, as appropriate. Descriptive statistics will be used for feasibility and usability outcomes, including free-text comments, implementation rate of treatment options presented by Optima-D, adverse events, and continuation of tool use.

Missing data will not be imputed in the primary analysis, and all available data will be used under the assumption that data are missing at random. Complete-case analyses will be conducted as sensitivity analyses. Because this is a pilot/feasibility randomized controlled trial, the analyses will primarily focus on estimating effect sizes, 95% confidence intervals, feasibility outcomes, and safety, rather than on definitive hypothesis testing. All statistical tests will be two-sided, with a significance level of 0.05. No formal adjustment for multiple comparisons will be applied to secondary outcomes, which will be interpreted as exploratory. Statistical analyses will be performed using R, SPSS, SAS, Stata, or Python. No interim analysis is planned.

#### Data collection and management

A unique research ID will be assigned to each participant at the time of informed consent, and personally identifiable information will be excluded from the analysis dataset. All data except the SDM-Q will be entered into Optima-D and transferred securely to the Amazon Web Services cloud. Only the MBAIC study team will have access to the full study data, including the research IDs. Paper forms, such as original participant consent forms, case report forms, and SDM-Q/SDM-Q-Doc forms, will be kept strictly confidential at each research site under the management of the site data manager. Any inappropriate or missing data entries will be checked once a week. Periodic meetings will be held with each study site to discuss issues related to the conduct of the study. If participants discontinue the study or deviate from the study protocol, the collected data from the applicable patients will be included in the analysis unless the participant requests that his or her data not be used.

In accordance with the CONSORT extension for pilot and feasibility trials, operational feasibility metrics—including recruitment rate, data collection completeness, and protocol fidelity (such as potential contamination between arms)—will also be recorded and reported alongside the trial outcomes.

#### Study monitoring

No independent data monitoring committee will be established for this study, given its pilot/feasibility design and the relatively low-risk nature of the intervention. However, the coordinating team will oversee quality control of trial procedures through weekly study team meetings, regular review of recruitment status, protocol adherence, and data completeness. The principal investigator will participate in these meetings.

#### Reporting of adverse events

All adverse events reported spontaneously by patients or observed by the treating psychiatrist will be recorded regardless of their relationship with this study. If patients experience any health problems as a result of participation in this study, the treating psychiatrist will promptly provide necessary treatment. When a serious adverse event occurs, the treating psychiatrist must take necessary measures in accordance with the Standard Operating Procedures of Keio University Hospital and share information on the occurrence of the serious adverse event. Based on the Ethics Guideline for Clinical Research (Ministry of Health, Labour and Welfare, revised in 2021), a serious adverse event is defined as: 1) death; 2) a life-threatening event; 3) an event requiring hospitalization or extended hospitalization for treatment; 4) permanent or significant impairment or dysfunction; or 5) an event that causes birth defects in offspring.

#### Patient and public involvement

Neither patients nor the public were involved in the design, conduct, reporting, or dissemination plans of this study. However, the intervention was developed to support shared decision-making between patients and psychiatrists in routine clinical care.

#### Informed consent

Participants will provide written informed consent after full disclosure of the aim, potential risks and benefits, and procedures of the study based on written materials provided by a clinical psychologist in the MBAIC study team.

## DISCUSSION

The MBAIC study aims to evaluate the clinical utility of Measurement-Based and AI-Supported Care using Optima-D in a multicenter, open-label, randomized controlled trial. Measurement-Based Care (MBC) is a core element of evidence-based practice in the treatment of depression. Optima-D, an AI-supported tool for depression treatment developed in our previous study 7), includes a remission prediction model, a measurement-based care function for regular monitoring of depressive symptoms, and a function that supports clinicians in referring to clinical guidelines and expert consensus when considering treatment options. By enabling psychiatrists and patients to share longitudinal changes in depressive symptoms and estimated remission probabilities, Optima-D may facilitate shared decision-making and timely treatment review in routine depression care. The MBAIC study aims to evaluate the clinical utility of Measurement-Based and AI-Supported Care using Optima-D in a multicenter, open-label, randomized controlled trial. This study has several limitations. First, the inclusion of only two study sites may limit the generalizability of the findings. Second, given the pragmatic nature of this trial, participants will present with diverse psychiatric histories. Various unmeasured confounders—such as the duration of prior therapeutic relationships, specific past treatments, and changes in social circumstances— may influence baseline satisfaction scores and potentially lead to a ceiling/ floor effect in some patients. While these inherent real-world complexities cannot be fully controlled, they will be carefully accounted for when interpreting the final outcomes. Despite these limitations, the Measurement-Based and AI-Supported Care model evaluated in this study has the potential to support appropriate clinical decision-making and timely interventions for both physicians and patients in depression care. Ultimately, the findings of this study are expected to contribute to the broader implementation of Measurement-Based Care in routine clinical practice for depression.

### Current study status

The MBAIC study began recruiting patients with major depressive disorder in April 2025, and recruitment was completed in March 2026. All data have been registered, and the dataset is currently undergoing cleaning.

### Ethics and dissemination

This study has been approved by the ethics review committees of Keio University School of Medicine and Himorogi Psychiatric Institute. Any amendment to the protocol will be reviewed by each Ethics Committee. The results of the study will be disseminated at several domestic or international conferences and as published articles in peer-reviewed journals.

## Data Availability

All data produced in the present study are available upon reasonable request to the authors.

## AUTHORS’ CONTRIBUTIONS

TK conceived and designed the study. YKob and NTT drafted the protocol of this study. TK, KS, YH and YKon refined the study protocol. NTT will conduct the statistical analysis. TK is responsible for the study management of this study. NTT, KS, YH, YKon, YKob, KS, MH and NN are responsible for recruitment, collecting data, and liaising with the recruitment site. TK and SH are the directors of each study site and are in charge of on-site management of the study. All authors critically reviewed and approved the final version of the manuscript for submission.

## SPIRIT 2025 checklist of items to address in a randomized trial protocol*

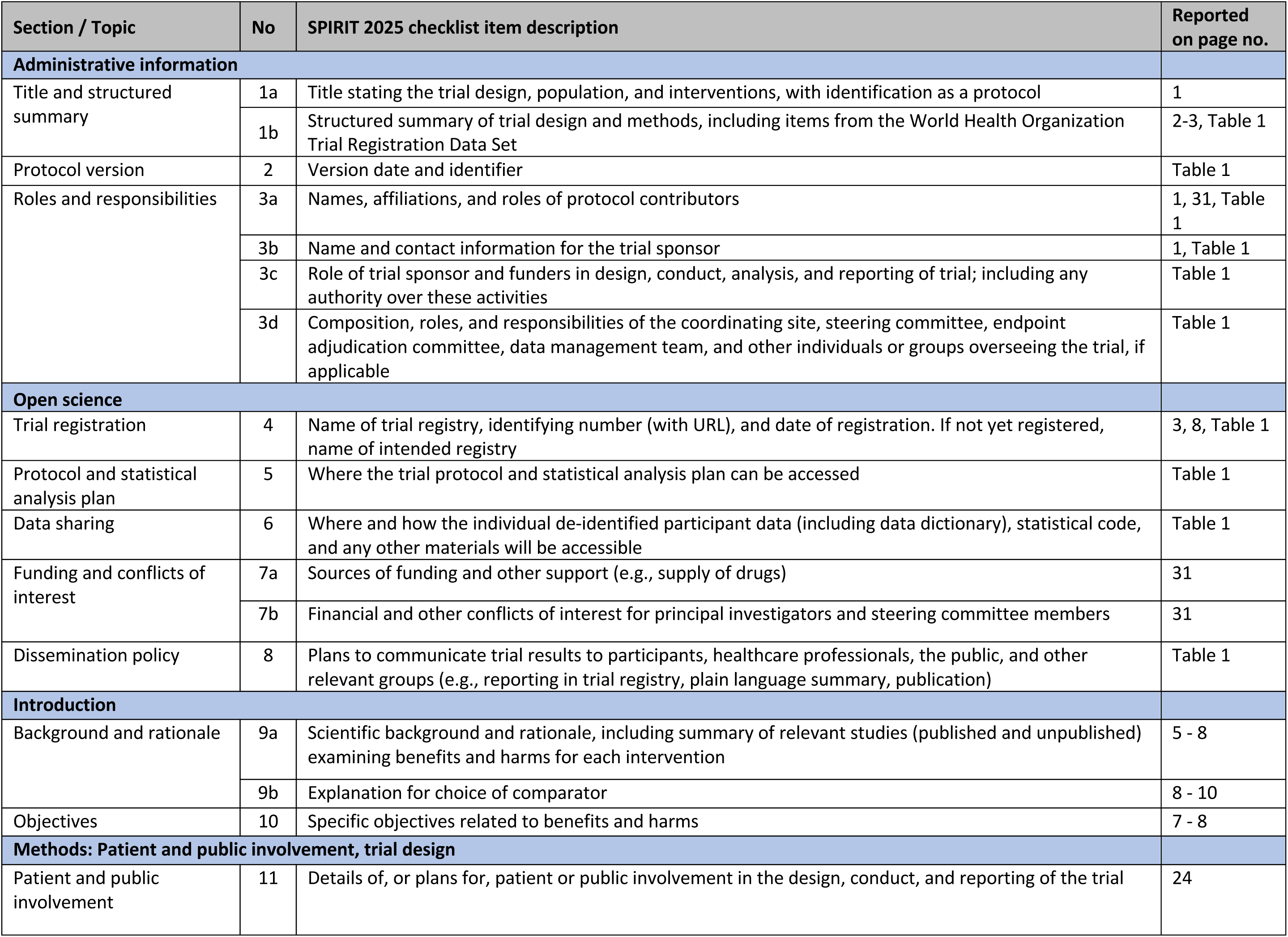
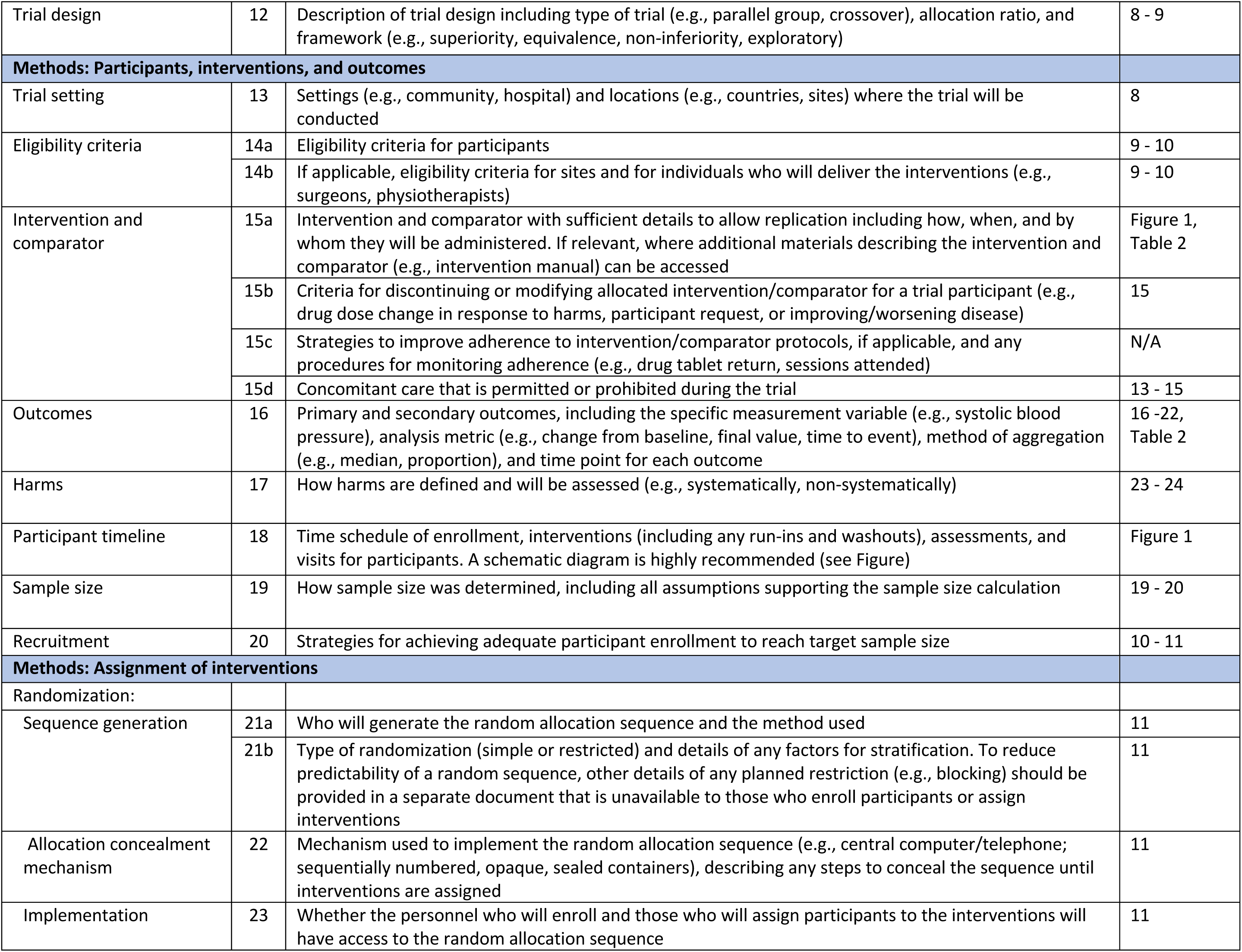
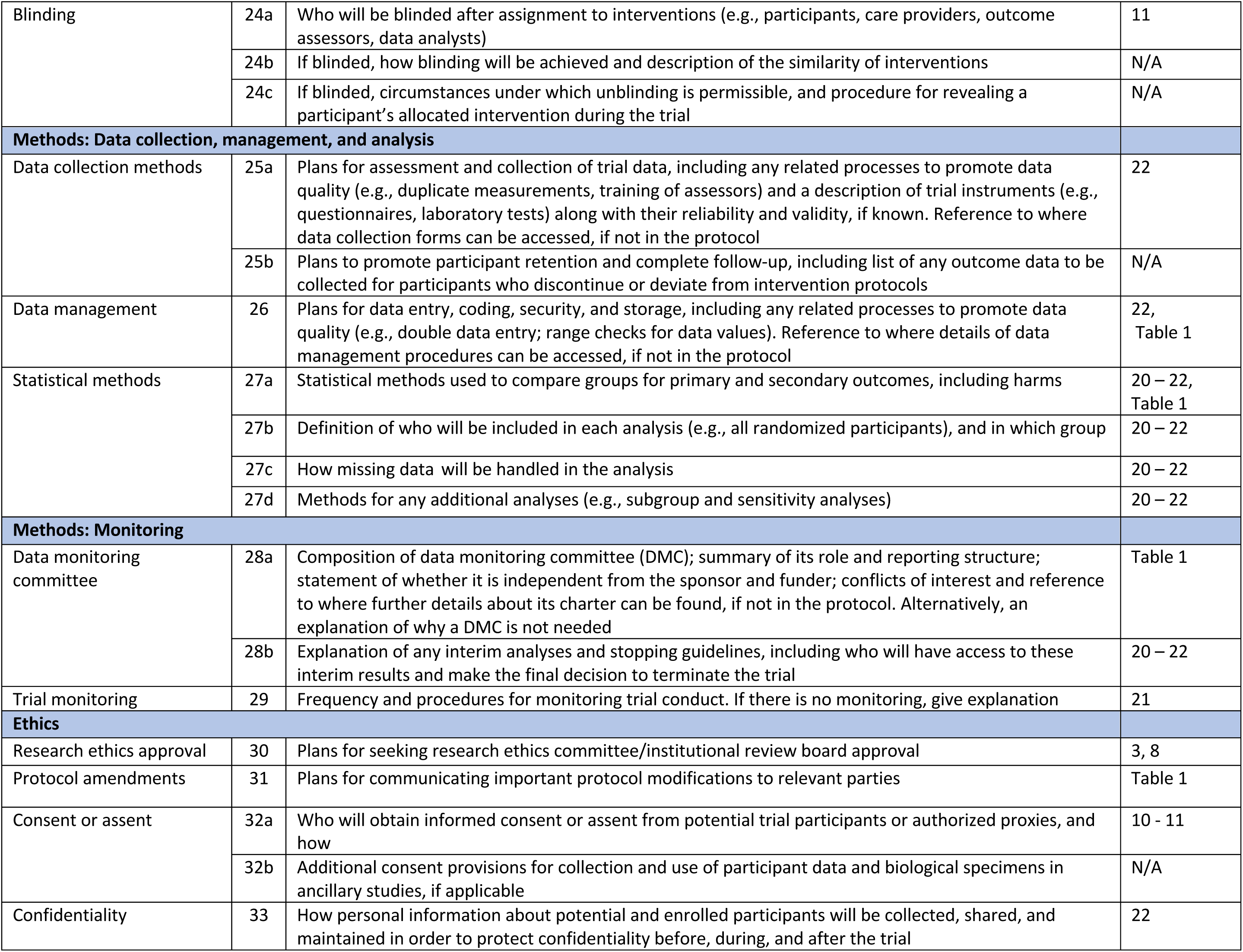
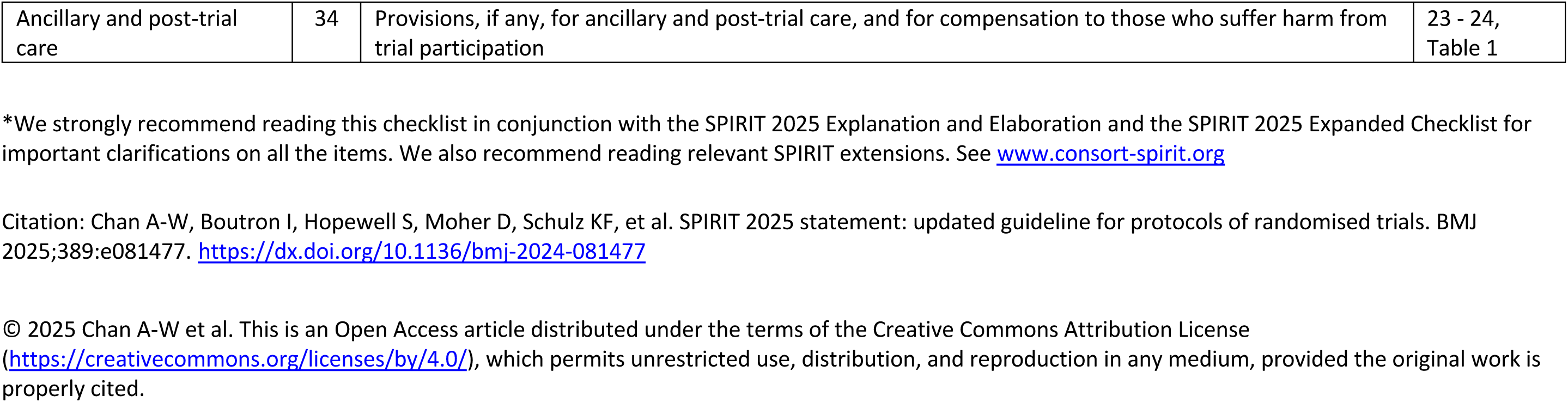

| **Section / Topic** | **No** | **SPIRIT 2025 checklist item description** | **Reported on page no.** |
|---|---|---|---|
| **Administrative information** |  |  |  |
| Title and structured summary | 1a | Title stating the trial design, population, and interventions, with identification as a protocol | 1 |
|  | 1b | Structured summary of trial design and methods, including items from the World Health Organization Trial Registration Data Set | 2-3, Table 1 |
| Protocol version | 2 | Version date and identifier | Table 1 |
| Roles and responsibilities | 3a | Names, affiliations, and roles of protocol contributors | 1, 31, Table 1 |
|  | 3b | Name and contact information for the trial sponsor | 1, Table 1 |
|  | 3c | Role of trial sponsor and funders in design, conduct, analysis, and reporting of trial; including any authority over these activities | Table 1 |
|  | 3d | Composition, roles, and responsibilities of the coordinating site, steering committee, endpoint adjudication committee, data management team, and other individuals or groups overseeing the trial, if applicable | Table 1 |
| **Open science** |  |  |  |
| Trial registration | 4 | Name of trial registry, identifying number (with URL), and date of registration. If not yet registered, name of intended registry | 3, 8, Table 1 |
| Protocol and statistical analysis plan | 5 | Where the trial protocol and statistical analysis plan can be accessed | Table 1 |
| Data sharing | 6 | Where and how the individual de-identified participant data (including data dictionary), statistical code, and any other materials will be accessible | Table 1 |
| Funding and conflicts of interest | 7a | Sources of funding and other support (e.g., supply of drugs) | 31 |
|  | 7b | Financial and other conflicts of interest for principal investigators and steering committee members | 31 |
| Dissemination policy | 8 | Plans to communicate trial results to participants, healthcare professionals, the public, and other relevant groups (e.g., reporting in trial registry, plain language summary, publication) | Table 1 |
| **Introduction** |  |  |  |
| Background and rationale | 9a | Scientific background and rationale, including summary of relevant studies (published and unpublished) examining benefits and harms for each intervention | 5 - 8 |
|  | 9b | Explanation for choice of comparator | 8 - 10 |
| Objectives | 10 | Specific objectives related to benefits and harms | 7 - 8 |
| **Methods: Patient and public involvement, trial design** |  |  |  |
| Patient and public involvement | 11 | Details of, or plans for, patient or public involvement in the design, conduct, and reporting of the trial | 24 |
| Trial design | 12 | Description of trial design including type of trial (e.g., parallel group, crossover), allocation ratio, and framework (e.g., superiority, equivalence, non-inferiority, exploratory) | 8 - 9 |
| **Methods: Participants, interventions, and outcomes** |  |  |  |
| Trial setting | 13 | Settings (e.g., community, hospital) and locations (e.g., countries, sites) where the trial will be conducted | 8 |
| Eligibility criteria | 14a | Eligibility criteria for participants | 9 - 10 |
|  | 14b | If applicable, eligibility criteria for sites and for individuals who will deliver the interventions (e.g., surgeons, physiotherapists) | 9 - 10 |
| Intervention and comparator | 15a | Intervention and comparator with sufficient details to allow replication including how, when, and by whom they will be administered. If relevant, where additional materials describing the intervention and comparator (e.g., intervention manual) can be accessed | Figure 1, Table 2 |
|  | 15b | Criteria for discontinuing or modifying allocated intervention/comparator for a trial participant (e.g., drug dose change in response to harms, participant request, or improving/worsening disease) | 15 |
|  | 15c | Strategies to improve adherence to intervention/comparator protocols, if applicable, and any procedures for monitoring adherence (e.g., drug tablet return, sessions attended) | N/A |
|  | 15d | Concomitant care that is permitted or prohibited during the trial | 13 - 15 |
| Outcomes | 16 | Primary and secondary outcomes, including the specific measurement variable (e.g., systolic blood pressure), analysis metric (e.g., change from baseline, final value, time to event), method of aggregation (e.g., median, proportion), and time point for each outcome | 16 -22, Table 2 |
| Harms | 17 | How harms are defined and will be assessed (e.g., systematically, non-systematically) | 23 - 24 |
| Participant timeline | 18 | Time schedule of enrollment, interventions (including any run-ins and washouts), assessments, and visits for participants. A schematic diagram is highly recommended (see Figure) | Figure 1 |
| Sample size | 19 | How sample size was determined, including all assumptions supporting the sample size calculation | 19 - 20 |
| Recruitment | 20 | Strategies for achieving adequate participant enrollment to reach target sample size | 10 - 11 |
| **Methods: Assignment of interventions** |  |  |  |
| Randomization: |  |  |  |
| Sequence generation | 21a | Who will generate the random allocation sequence and the method used | 11 |
|  | 21b | Type of randomization (simple or restricted) and details of any factors for stratification. To reduce predictability of a random sequence, other details of any planned restriction (e.g., blocking) should be provided in a separate document that is unavailable to those who enroll participants or assign interventions | 11 |
| Allocation concealment mechanism | 22 | Mechanism used to implement the random allocation sequence (e.g., central computer/telephone; sequentially numbered, opaque, sealed containers), describing any steps to conceal the sequence until interventions are assigned | 11 |
| Implementation | 23 | Whether the personnel who will enroll and those who will assign participants to the interventions will have access to the random allocation sequence | 11 |
| Blinding | 24a | Who will be blinded after assignment to interventions (e.g., participants, care providers, outcome assessors, data analysts) | 11 |
|  | 24b | If blinded, how blinding will be achieved and description of the similarity of interventions | N/A |
|  | 24c | If blinded, circumstances under which unblinding is permissible, and procedure for revealing a participant’s allocated intervention during the trial | N/A |
| **Methods: Data collection, management, and analysis** |  |  |  |
| Data collection methods | 25a | Plans for assessment and collection of trial data, including any related processes to promote data quality (e.g., duplicate measurements, training of assessors) and a description of trial instruments (e.g., questionnaires, laboratory tests) along with their reliability and validity, if known. Reference to where data collection forms can be accessed, if not in the protocol | 22 |
|  | 25b | Plans to promote participant retention and complete follow-up, including list of any outcome data to be collected for participants who discontinue or deviate from intervention protocols | N/A |
| Data management | 26 | Plans for data entry, coding, security, and storage, including any related processes to promote data quality (e.g., double data entry; range checks for data values). Reference to where details of data management procedures can be accessed, if not in the protocol | 22,<br>Table 1 |
| Statistical methods | 27a | Statistical methods used to compare groups for primary and secondary outcomes, including harms | 20 – 22, Table 1 |
|  | 27b | Definition of who will be included in each analysis (e.g., all randomized participants), and in which group | 20 – 22 |
|  | 27c | How missing data will be handled in the analysis | 20 – 22 |
|  | 27d | Methods for any additional analyses (e.g., subgroup and sensitivity analyses) | 20 – 22 |
| **Methods: Monitoring** |  |  |  |
| Data monitoring committee | 28a | Composition of data monitoring committee (DMC); summary of its role and reporting structure; statement of whether it is independent from the sponsor and funder; conflicts of interest and reference to where further details about its charter can be found, if not in the protocol. Alternatively, an explanation of why a DMC is not needed | Table 1 |
|  | 28b | Explanation of any interim analyses and stopping guidelines, including who will have access to these interim results and make the final decision to terminate the trial | 20 – 22 |
| Trial monitoring | 29 | Frequency and procedures for monitoring trial conduct. If there is no monitoring, give explanation | 21 |
| **Ethics** |  |  |  |
| Research ethics approval | 30 | Plans for seeking research ethics committee/institutional review board approval | 3, 8 |
| Protocol amendments | 31 | Plans for communicating important protocol modifications to relevant parties | Table 1 |
| Consent or assent | 32a | Who will obtain informed consent or assent from potential trial participants or authorized proxies, and how | 10 - 11 |
|  | 32b | Additional consent provisions for collection and use of participant data and biological specimens in ancillary studies, if applicable | N/A |
| Confidentiality | 33 | How personal information about potential and enrolled participants will be collected, shared, and maintained in order to protect confidentiality before, during, and after the trial | 22 |
| Ancillary and post-trial care | 34 | Provisions, if any, for ancillary and post-trial care, and for compensation to those who suffer harm from trial participation | 23 - 24, Table 1 |

\*We strongly recommend reading this checklist in conjunction with the SPIRIT 2025 Explanation and Elaboration and the SPIRIT 2025 Expanded Checklist for important clarifications on all the items. We also recommend reading relevant SPIRIT extensions. See www.consort-spirit.org
Citation: Chan A-W, Boutron I, Hopewell S, Moher D, Schulz KF, et al. SPIRIT 2025 statement: updated guideline for protocols of randomised trials. BMJ 2025;389:e081477. https://dx.doi.org/10.1136/bmj-2024-081477
© 2025 Chan A-W et al. This is an Open Access article distributed under the terms of the Creative Commons Attribution License (https://creativecommons.org/licenses/by/4.0/), which permits unrestricted use, distribution, and reproduction in any medium, provided the original work is properly cited.

